# Beyond Learned Nonuse: Structural Connectivity Within Attentional and Premotor Networks Predicts Paretic Arm Use Post-stroke

**DOI:** 10.64898/2026.11.22.26368712

**Authors:** Lynne V. Gauthier, Mohammed H. Rafiei, Sam Kalnitsky, Ian Madybur

## Abstract

**Background:** Reduced spontaneous use of the paretic arm after stroke is often attributed to learned nonuse, but neurological mechanisms may also contribute. This paper examines whether disconnection of brain structures implicated in motor neglect predicts nonuse of a paretic arm.

**Methods:** We analyzed retrospective data from 102 stroke survivors with chronic mild-to-moderate upper-extremity hemiparesis. The Network Modification (NeMo) tool estimated white matter connectivity disruption by superimposing normalized lesion tracings onto the diffusion tractograms of 73 reference brains. Nonuse was quantified as the residual difference between observed daily arm use (Motor Activity Log) and motor capacity (Wolf Motor Function Test). Extreme learning machine models evaluated how white matter connectivity disruption within combinations of up to 20 brain regions predicted nonuse. Leave-one-subject-out cross-validation examined model fit (R²). Results were additionally compared with a voxel-based lesion-symptom mapping analysis.

**Results:** Among 1,048,575 candidate subsets, 48 combinations of 8–16 brain regions predicted more than 90% of the variance in nonuse (cross-validated R² > 0.90). The most frequently selected regions were the ipsilesional thalamus, inferior parietal lobule, superior temporal gyrus, and midcingulate cortex, as well as the contralesional middle frontal gyrus and cuneus. Traditional voxel-based lesion-symptom mapping similarly revealed greater nonuse following lesions to inferior parietal lobule, superior temporal gyrus, and posterior cingulate.

**Conclusions:** Results are consistent with a biological contribution to nonuse involving disruption to attentional and premotor neural networks.

## INTRODUCTION

Stroke and brain injury can cause two interrelated, but separate, types of motor deficit.^1^ One is reduced motor capacity that mostly results from corticospinal tract damage.^2–6^ The other is reduced motor behavior, whereby an arm is infrequently used despite preserved motor capacity.^1,7^

Deficits in motor behavior post-stroke are theorized to result from an operant conditioning process termed learned nonuse.^7^ In the first few days post-injury, initial motor deficits are often profound. Attempts to use the more affected extremity would therefore be largely unsuccessful, promoting less frequent attempts with the weaker arm and greater reliance on the stronger arm. While function can return rapidly within the first few weeks,^8^ there often remains a disconnect between motor ability and spontaneous arm use,^1^ consistent with the learned nonuse formulation (Supplemental Figure S1).^7^

The strongest support for the learned nonuse theory arises from basic research with nonhuman primates. Animals with unilaterally sensory deafferented limbs no longer spontaneously used the affected limb, though they retained full motor capacity.^9,10^ According to Taub’s theory of learned nonuse, loss of sensory feedback resulted in poorer performance upon initial attempts to use the affected limb (punishment), while compensation with the intact limb resulted in efficient motor execution (positive reinforcement). In support of this theory, when behavioral constraints were reversed by temporarily immobilizing the intact limb and rewarding use of the deafferented limb, the animals regained efficient movement and continued to use the limb spontaneously following the intervention.^10^

Taub’s prior monkey research made clear that arm use can be influenced by behavioral conditioning. However, brain lesions differ from deafferentation in that they affect the structural connectivity between different brain regions. It is plausible that disordered/truncated communication between brain regions could also produce deficits in motor initiation, resulting in a behavioral deficit that is indistinguishable from *learned* nonuse. In support of a potential neurological accounting of nonuse, cases of extreme motor neglect have been documented in which an arm is not used after brain injury despite intact muscle strength, reflexes, and sensation.^11–17^ A heterogeneous and likely complex network of brain regions has been implicated in motor neglect and directional hypokinesia, including the temporal lobe,^12,13,18–21^ cingulate cortex,^19,21–24^ parietal lobe,^12,14,19–21^ thalamus,^12,19,20,25,26^ frontal lobe,^12–15,17,19,20,24,25,27–31^ and basal ganglia.^19,25,27,31^

While nonuse has been attributed to both behavioral operant conditioning^10^ and neurological factors,^11,12^ their relative contributions remain unknown. The hypothesis examined here is that nonuse of the affected side could be accounted for, in part, by the same neural mechanisms underlying motor neglect. New machine learning methods and image analysis techniques are employed to quantify the association between reduced brain connectivity and reduced use of a hemiparetic upper extremity post-stroke.

## METHODS

### Participants

Data were obtained from a retrospective sample of 105 individuals with chronic (>6 months) mild to moderate upper extremity hemiparesis who underwent T1-weighted MRI during prior studies by Taub and Gauthier (2R01HD034273: NCT00059696, AHA60034699: NCT01725919). All had mild to moderate motor deficits, as reflected by the following minimum motor criteria: shoulder flexion and abduction ≥ 45°, elbow extension ≥ 20° from a 90° flexed starting position, wrist extension ≥ 10° from a fully flexed starting position, active extension of at least two fingers (> 0°), extension or abduction of thumb ≥ 10°. All had cognitive capacity to consent to study participation.

### Measurement of Nonuse

Nonuse reflects use of an affected upper extremity that is lower than expected given their motor capacity. For this retrospective analysis, nonuse is operationalized as the daily use of the upper extremity (assessed via the Motor Activity Log) relative to a person’s upper extremity capacity (assessed via the Wolf Motor Function Test performance time metric^32,33^). Mean performance time scores (range 2.3 – 88 s) were log-squared transformed to lessen positive skew [WMFT = log_10_(mean performance time)^2^]. Motor Activity Log (MAL) scores were calculated by averaging the quality of movement ratings across the 28 items.^34^ After regressing the MAL onto the Wolf Motor Function Test (WMFT) scores, the regression residuals values served as a proxy of nonuse. Positive residuals indicate that an individual has higher daily use than would be expected given his/her motor ability, whereas negative residuals indicate that use was not commensurate with ability.

### Measurement of Connectivity Disruption

Lesion-associated structural disconnection was estimated using the Network Modification (NeMo) tool.^35^ This tool estimates the extent to which connectivity in each brain region is disrupted by mapping the lesion onto DTI fiber tract images from 73 normal reference brains. This four step process is outlined below.

#### Step 1: Trace Damage on T1-Weighted Scans

Lesions of each participant were traced manually using MRIcron on T1-weighted images with approximately 1 mm^3^ resolution by trained raters (intrarater and interrater reliability ICC>0.9). Lesions were defined as damaged tissue that appears dark on a T1-weighted image. Additionally, regions including partially damaged tissue were traced and saved separately. Partial damage appears as reduced T1-weighted signal intensity within white matter that surrounds a lesion,^36^ linked to axonal/myelin loss^37^ and hypoperfusion.^38^ This partial damage to peri-infarct regions cannot be altogether ignored when examining the behavioral impacts of infarction, as it appears to contribute to disability and motor deficit.^36,39,40^ While examining T2-FLAIR hyperintensities is an established method of measuring damage surrounding a lesion, hypointensities on T1-weighted images have been investigated as a proxy for white matter lesion burden,^41^ and were thus used here given their greater availability in this retrospective dataset.

#### Step 2: Estimate Extent of Structural Disruption within Partially Damaged Peri-Infarct Regions

Hypointensities vary in their T1-weighted intensity (i.e., tissue immediately adjacent to the lesion typically appears darker than that further away from the lesion) and their underlying pathology. To estimate the extent of structural disruption within partially damaged tissue, we calculated a ratio of observed versus expected T1 intensities. The expected image intensity was determined by calculating the mean intensity of each tissue class from within a homologous region of the less affected hemisphere, following segmentation/normalization of the T1-weighted image to a symmetrical older adult brain template^42^ in SPM12. The extent of structural disruption was estimated by dividing the observed T1-weighted intensity by the expected T1-weighted intensity for the relevant tissue class. For example, if the T1-weighted signal for a particular white matter brain voxel was half of what was expected (from the homologous white matter voxels), the estimated damage for that voxel would be 50%. The fully damaged and partially damaged image files were then merged and assigned values between –1 and 0 to represent the estimate of tissue loss within each brain voxel (e.g., −1, −.5, and 0 would represent total loss, 50% damage, and no damage).

#### Step 3: Transform the Image Quantifying Structural Disruption into Standard MNI Space

The original T1-weighted images were normalized to a standard MNI template using SPM12’s combined segmentation/normalization procedure. Damaged voxels were masked during the normalization such that only intact tissue influenced the normalization parameters. An identical spatial transform was then applied to the merged lesion image, quantifying the extent of structural disruption within standard MNI space.

#### Step 4: Calculation of Connectivity Disruption

The Network Modification (NeMo) tool quantifies the extent to which damage disrupts connectivity within each of 116 regions in the Automated Anatomical Labeling (AAL) brain atlas.^35^ This tool uses an atlas of Diffusion Tensor Imaging (DTI) fiber tracts (termed tractograms) from 73 healthy individual reference brains to approximate the extent to which a lesion interferes with brain connectivity. The calculations are performed by normalizing the DTI tractograms for the reference brains to MNI T1 space, then calculating the proportion of disrupted white matter tracts connecting each region. This procedure is repeated 73 times (one iteration per healthy reference brain), resulting in 73 network disruption values for each brain region for each participant. The 73 values were averaged to estimate typical lesion-induced connectivity disruption in each brain region. Each participant thus received a percent disruption score for each of the 116 brain regions.

As some participants were right-side-affected and some were left-side-affected, brain regions were recoded from “left/right” to “ipsilesional/contralesional” to equate for deficit side in the between-subjects analysis. One limitation to recoding the data is subtle laterality differences in brain structure and function.^43,44^ However, there was no observed effect of lesion side on nonuse in our dataset, so the benefits of analyzing the data en masse (i.e., sample size) likely outweighed the drawbacks.

### Data Reduction and Machine-Learning Model

#### Data reduction: Adjustments for Computing Management

Examining all combinations of 116 brain regions (2^116^ − 1 ≃ 8.31 × 10^34^ possible combinations) is computationally astronomical. The number of regions included in the analysis was thus restricted to only 20 regions summarized in Table 2 (2^20^ − 1 = 1,048,575 combinations) for computational feasibility at The Ohio Super-computing Center.^45^ We first restricted the analysis to 83 regions in which at least 11 participants showed >0.1% structural connectivity disruption. Of these, more than 20 had been linked to underutilization of an affected limb after brain injury. Therefore, we selected 8 a priori ipsilesional brain regions encompassing the cingulate cortex,^19,21–24^ rolandic operculum,^12,21,22^ parietal supramarginal gyrus,^12,14,20,28^ inferior parietal lobule,^12,14,19–21,28^ superior temporal lobe,^12,13,18–21^ and thalamus^12,19,20,25,26^ given their most frequent association in the literature. Of the remaining 75 additional regions, we prioritized those that had linear slopes with absolute value greater than 4 between nonuse and disconnectivity, except for the biologically implausible contralesional superior occipital cortex. The final set comprised 20 regions.

#### Machine Learning Analytical Model

Machine learning was utilized because this class of techniques can capture complex non-linear patterns amongst the data.^46–48^ Extreme Learning Machine (ELM)^49,50^ is a three-layer artificial neural network that offers robust, accurate, and fast pattern recognition, achieving performance comparable to advanced deep learning models with substantially lower computational cost.^51,52^ ELM utilizes Kernel functions and statistical inverse calculation techniques to examine the extent to which the structural disconnectivity across different combinations of different brain regions predicts nonuse. A radial basis function kernel was selected because it effectively models complex nonlinear relationships without requiring prior assumptions about the functional form of the data, making it well suited to heterogeneous and potentially nonlinear interactions among distributed brain regions following stroke. We also examined the data using a linear kernel to determine whether nonuse can be more simply predicted by a linear combination of brain regions’ structural disconnectivity.

#### Extreme Learning Machine for Nonuse Pattern Discovery

For each of the 1,048,575 possible combinations of the 20 brain regions, the disconnectivity values from all participants served as inputs to the ELM, and the corresponding nonuse residual values served as the target outputs. Model performance was evaluated using leave-one-subject-out cross-validation where data from one participant was withheld for testing, while data from the remaining participants were used to train the ELM. This procedure was repeated until each participant had served once as the test case, yielding a predicted nonuse value for every participant. For each brain-region subset, predictive performance was quantified using pooled cross-validated R².

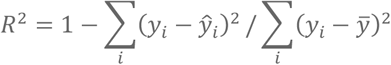

Here, *y_i_* is the observed nonuse residual, *ŷ_i_* is its leave-one-subject-out prediction, and *ȳ* is the mean observed residual across participants. Brain-region combinations were then ranked according to their R² values, with higher values indicating greater explanatory power for predicting nonuse. Regions with the greatest predictive utility would be included in a high percentage of combinations with the highest R² values and amongst more parsimonious combinations with high R² (i.e., those with fewer predictors).

### Comparison to traditional voxel-based lesion symptom mapping

A simple voxel-based lesion symptom mapping analysis was performed to explore anatomical correspondence with NeMo findings in the same sample. For each voxel in the standard MNI template, we conducted a two-tailed two-sample t-test comparing nonuse scores between participants with and without a lesion. Alpha for this exploratory analysis was set to 0.05 with no multiple comparison correction to minimize Type II error.

## RESULTS

### Participants and Data Fidelity

Two individuals were excluded from analysis based on poor scan quality. One participant was excluded for having a very small (.017 cm^3^) lower medulla lesion that did not overlap with NeMo’s tractogram reference set. The resulting sample of 102 participants had the following baseline participant characteristics (Table 1).

**Table 1:** Participant characteristics. Categorical variables are expressed as n (%). Continuous variables are expressed as mean (standard deviation) or median [interquartile range] when positively skewed.

| **Characteristic** | **Value (N=102)** |
|---|---|
| Age, y | 62.1 (12.8) |
| Sex, n (%) |  |
| Male | 60 (59%) |
| Female | 42 (41%) |
| Affected side, n (%) |  |
| Right | 53 (52%) |
| Left | 49 (48%) |
| Handedness, n (%) |  |
| Right | 86 (84%) |
| Left | 13 (13%) |
| Unknown | 3 (3%) |
| Time since stroke, y | 2.08 [1.17–4.83] |
| Motor Activity Log, mean Quality of Movement | 1.10 (0.70) |
| WMFT mean performance time per task, s | 14.21 [4.84–38.36] |
| Normalized lesion volume, cm<sup>3</sup> | 2.85 [0.81–13.96] |

WMFT = Wolf Motor Function Test

Consistent with our population of individuals with upper extremity hemiparesis, brain regions supplied by the middle cerebral artery have the highest concentration of lesions, with many overlapping the corticospinal tract (Supplemental Figure S2). There were no significant associations between nonuse and age, time since stroke, handedness, or affected side. Females had slightly greater nonuse than males [-0.15(0.60) vs 0.11(0.66), *t*=2.0, *p*=.048].

### Relationship between brain disconnection and nonuse

There were 48 combinations of 8-16 brain regions that captured more than 90% of the variability in nonuse (R^2^>0.9). Six brain regions were consistently among the most influential across four ranking criteria (Table 2): 1) selection rates within the top 48 combinations (Figure 1), 2) selection rates amongst the most parsimonious of the top combinations that contained no more than 9 brain regions, 3) proportion of the 519,232 combinations with between 3 and 15 brain regions accounting for greater than 60% of the variance in nonuse (R^2^>0.6), and 4) the same with R^2^>0.8. The final two criteria restricted models to 3–15 regions because smaller models performed poorly, whereas larger models included regions rarely selected in the best-fitting models. The most influential brain regions in the unaffected (contralesional) hemisphere were the cuneus and mid-frontal region (Table 2). In the affected (ipsilesional) hemisphere, the thalamus, inferior parietal, superior temporal, and cingulate were most influential (Table 2).

**Figure 1:**
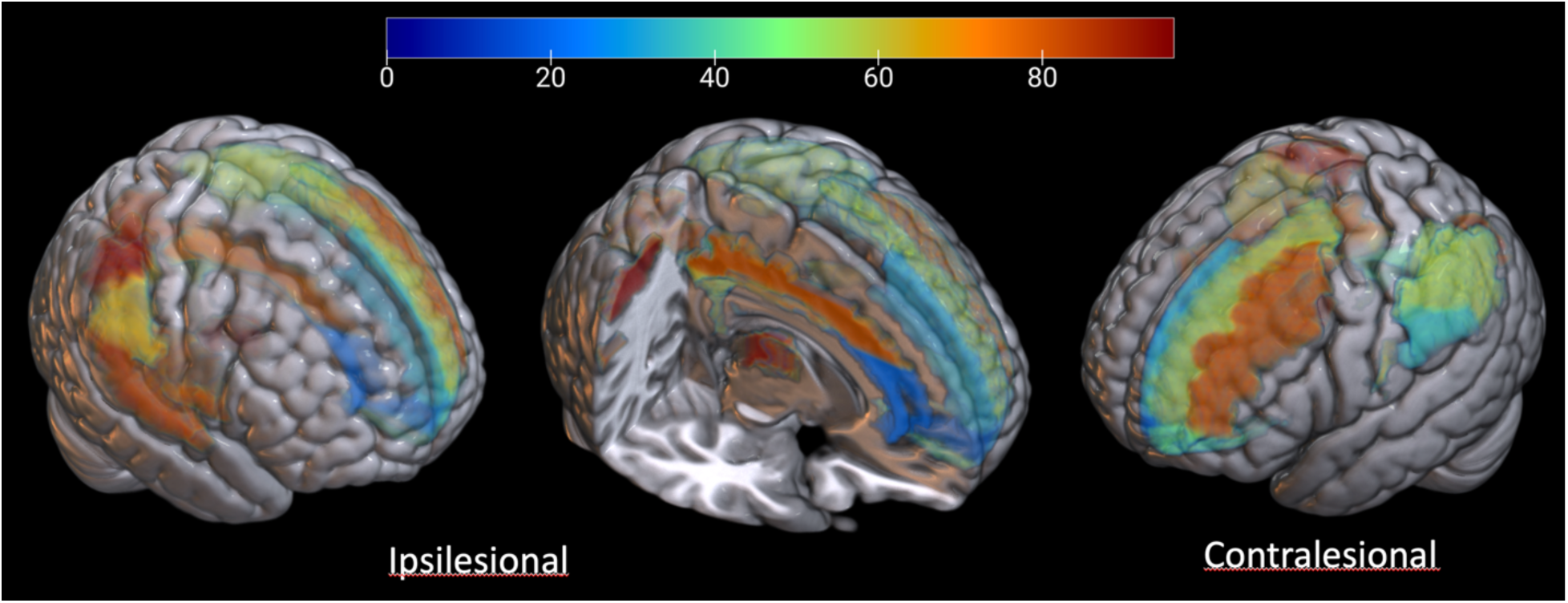
Selection rates (%) for each of the 20 brain regions within the top 48 combinations visualized with MRIcroGL software. The warmer colors represent higher selection rates (greater inclusion) of that brain region within the top 48 combinations with R^2^>0.9. Noncolored regions were not included in the analysis.

**Table 2:** Ranking of brain regions in the ipsilesional and contralesional hemispheres, respectively, by their predictive utility. The most influential regions are in bold font. All numbers are expressed as %. The first two columns illustrate the frequency of that brain region being selected within all models with R^2^>0.9 (top 48 models) and amongst the subset of models with R^2^>0.9 that involved no more than 9 brain regions (6 models), respectively. The latter two columns reflect the percentage of the 519,232 combinations with 3-15 predictors that yielded R^2^>0.6 and R^2^>0.8, respectively. For example, 11% of the combinations involving the thalamus yielded R^2^>0.6 whereas only 5% of the combinations that included anterior cingulate exceeded this threshold.

| **Region of Interest** | **Top 48 models (R<sup>2</sup>>.9)** | **Top 6 models with R<sup>2</sup>>.9 and <10 predictors** | **Models with R<sup>2</sup>>.6 and 3-15 predictors** | **Models with R<sup>2</sup>>.8 and 3-15 predictors** |
|---|---|---|---|---|
| ***Ipsilesional Hemisphere*** |  |  |  |  |
| **Thalamus** | 96 | 100 | 11 | 0.28 |
| **Inferior parietal lobule** | 96 | 100 | 9 | 0.29 |
| **Superior temporal gyrus** | 88 | 67 | 7 | 0.28 |
| **Midcingulate area** | 83 | 50 | 7 | 0.22 |
| Rolandic Operculum | 85 | 33 | 6 | 0.25 |
| Supramarginal gyrus | 65 | 50 | 5 | 0.14 |
| Posterior cingulate | 63 | 33 | 6 | 0.20 |
| Anterior cingulate | 19 | 17 | 5 | 0.07 |
| ***Contralesional Hemisphere*** |  |  |  |  |
| **Middle frontal gyrus** | 85 | 83 | 9 | 0.25 |
| **Cuneus** | 88 | 83 | 9 | 0.26 |
| Transverse Temporal (Heschl) gyrus | 67 | 17 | 6 | 0.21 |
| Angular gyrus | 60 | 0 | 8 | 0.22 |
| Superior frontal gyrus | 60 | 83 | 6 | 0.17 |
| Inferior parietal lobule | 58 | 17 | 7 | 0.20 |
| Posterior cingulate | 46 | 50 | 6 | 0.12 |
| Superior frontal gyrus, orbital part | 46 | 33 | 5 | 0.08 |
| Supramarginal gyrus | 38 | 17 | 7 | 0.16 |
| Medial frontal gyrus | 35 | 33 | 5 | 0.12 |
| Medial orbitofrontal cortex | 19 | 17 | 4 | 0.14 |
| Rolandic operculum | 0 | 0 | 6 | 0.08 |

The relationship between structural connectivity and nonuse was complex and better described by nonlinear models (fewer linear-kernel models than RBF models exceeded the reported R2>0.6 threshold, Supplemental Figure S3). Only ipsilesional thalamic disruption showed a (weak) direct linear association with greater nonuse (slope = 4.1, *p* =0.04, *r*=0.20).

### Comparison to traditional voxel-based lesion symptom mapping

Traditional voxel-based lesion symptom mapping showed significantly greater nonuse when the inferior parietal lobule, superior temporal gyrus, and posterior cingulate were lesioned (Supplemental Figure S4).

## DISCUSSION

The strong association between structural disconnection and spontaneous arm use supports the hypothesis that nonuse could be biologically based, at least in part. A complex network of structurally connected brain regions has been implicated in nonuse, including ipsilesional thalamus,^12,19,20,25,26^ superior temporal lobe,^12,13,19,21^ cingulate cortex,^19,21–24^ and inferior parietal regions^12,19–21^ that have been previously linked to motor neglect. The thalamus is part of the basal ganglia system critical for subconscious action selection and attention, with excitatory connections to the motor cortex.^26^ Superior temporal lobe and inferior parietal regions are critical for attention.^20,21,28,53^ The midcingulate area is a major part of the medial motor system that receives afferents from the thalamus, superior temporal lobe, and inferior parietal regions^21^ and projects to premotor and motor systems.^23,24^

Within the less affected (contralesional) hemisphere, disconnectivity of the mid frontal gyrus and cuneus were most strongly linked to nonuse. The middle frontal gyrus participates in attentional control, action selection, motor intention, and goal-directed behavior.^12,13,15,19,20,25,28,31^ In a healthy brain, transcallosal inhibition of these premotor areas prevent the motor programs of one hand from interfering with movements of the other hand.^54^ Neurological damage can yield imbalanced inhibition, allowing intrusion of motor plans from the opposite arm and suppressing movement of the more affected upper extremity even when corticospinal motor pathways are preserved.^13,14,25,55^ The cuneus’ association with nonuse may result from interrupted visual attentional cuing or serve as a marker of more extensive neurological damage that incidentally disrupts a distal brain structure in the opposite hemisphere.

Altogether, nonuse appears to reflect disconnection within attentional and premotor pathways that are largely distinct from the corticospinal pathways underlying motor impairment.^2–6^ Consistent with this formulation, performance on tests of attention and arousal^56^ and grey matter density in middle frontal gyrus bilaterally^57^ predict greater use of a paretic arm post-stroke. Therapy-induced improvements in everyday arm use are also only achieved when behavioral techniques such as contracting, self-monitoring, feedback, action planning, and problem solving promote greater awareness and attention to the paretic arm.^58,59^ Behavioral therapies, such as Constraint-induced Movement therapy (CI therapy) likely target attentional and premotor brain regions to mitigate the behavioral deficit, with proportional increases to grey matter density in bilateral premotor regions.^60^ People with greater grey matter density in ipsilesional inferior parietal cortex also show greater improvements in arm use in response to CI therapy.^57^ Connectivity within attentional and premotor networks is also particularly well developed in professional athletes, who presumably display enhanced habitual motor responses to sport-specific sensory input. Professional athletes have greater functional connectivity in mostly the same regions whose structural disconnection predicted nonuse: medial frontal regions and contralateral cingulate, inferior parietal lobule, and fusiform gyrus.^61^

Our findings reinforce a double dissociation between arm use and motor capacity. Prior work demonstrated that grey matter density in the cerebellum, supplementary motor area, and along the corticospinal tract (e.g., cerebral peduncles, pons, medulla) predicted greater restoration of motor capacity from intensive motor training^57^ while this training had little influence on everyday arm use^58^ or grey matter density^60^ in the absence of behavioral intervention. This dissociation in the neural networks associated with nonuse vs motor impairment may explain why enhanced motor capacity from intensive restorative therapies, e.g. repetitive task practice, rarely carries over into improved everyday arm use.^58^ Neurorestorative treatments may need to incorporate behavioral intervention to additionally train attention, action selection, and task initiation for adequate carry-over of motor gains to daily activities.

The newer connectivity-based computational approach applied here extends prior research in several important ways. First, both extent of nonuse and brain network disruption are quantified, allowing for more nuanced examination of brain-behavior relationships across a more representative clinical spectrum. Most prior knowledge was derived from case studies,^13,16,17,24^ animal studies,^21,29^ or case control lesion mapping studies with dichotomous clinical outcomes (e.g., presence vs absence of profound motor neglect).^22,25,27,53^ Second, this approach allows intact but partially disconnected brain regions to be included in the model, while traditional voxel-based lesion–symptom mapping can only evaluate brain regions with substantial lesion burden. Third, a connectivity-based approach better reflects our current understanding that similar symptoms can result from lesions in different regions, while focal lesions can interrupt communication with distal brain regions.^62,63^ Conventional voxelwise lesion mapping does not explicitly represent the remote connectivity consequences of a lesion.^62^ Finally, advanced computational methods can represent complex and nonlinear structure-function relationships.

Several limitations should be considered when interpreting these findings. As with most neuroimaging studies, our analysis was cross-sectional and correlational; therefore, it cannot establish a causal relationship between disrupted white matter connectivity and nonuse.

Additionally, this approach cannot determine a simple direction of effect (e.g., whether greater disconnection is positively or negatively associated with nonuse), because it captures complex, nonlinear interactions among brain regions. Brain regions with minimal direct influence may have artificial predictive validity owing to their connectivity with other influential regions. The analysis also cannot account for compensatory neuroplasticity that may have occurred during the months or years between stroke onset and study participation.^63^ The NeMo methodology relies on diffusion data acquired at a 1.8 mm resolution, which may be insufficient to capture small fiber tracts. It also relies on probabilistic tractography, which may only partially resolve challenges associated with crossing or kissing fibers. Additionally, NeMo relies on estimates of average connectivity disruption that may over or underestimate that of each individual participant.^35^ Computational demands and the distribution of lesions within our sample limited the analysis to just 20 brain regions. Other regions not examined, such as the ipsilesional putamen,^25,27^ may also influence nonuse. Nevertheless, the strength of the association (R² > 0.90), despite limitations that would weaken it, supports a biological contribution to nonuse.

More cautious interpretation is warranted regarding predictive accuracy, anatomical specificity, and mechanism.

## Data Availability

The data and analysis codes are available via the below URL

https://studentuml-my.sharepoint.com/:f:/g/personal/lynne_gauthier_uml_edu/IgBDEKN31zc_TrhFHTsk2jWRAWukbDhZtq5AboB2UKtaRvM?e=pjHdgB

---

**Supplemental Figure S1:**
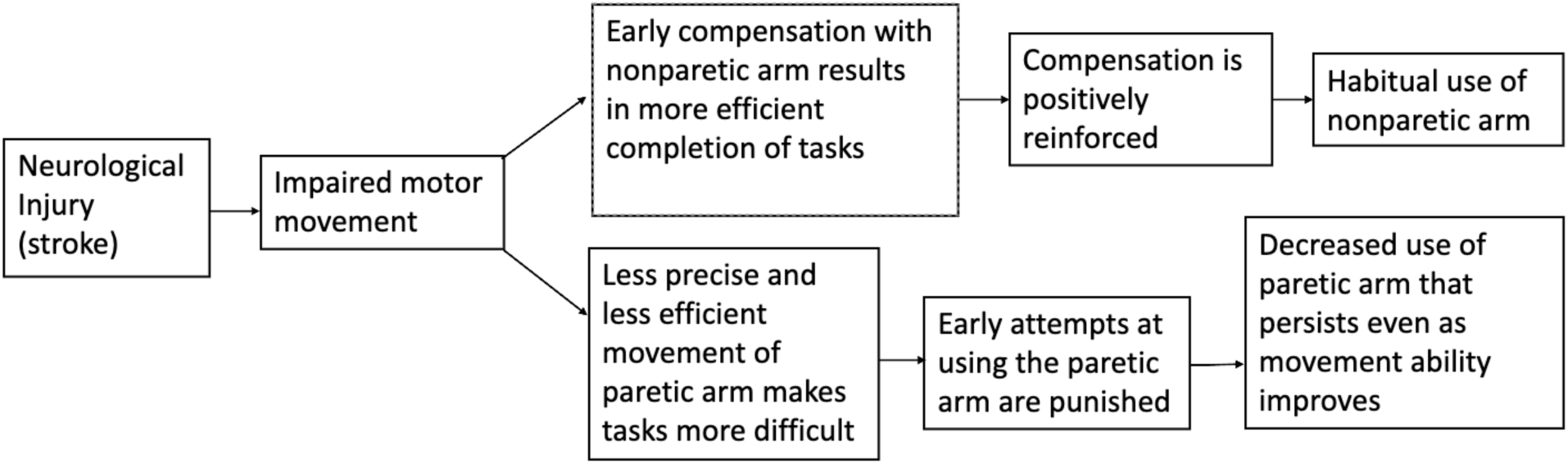
Theory of learned nonuse.

**Supplemental Figure S2:**
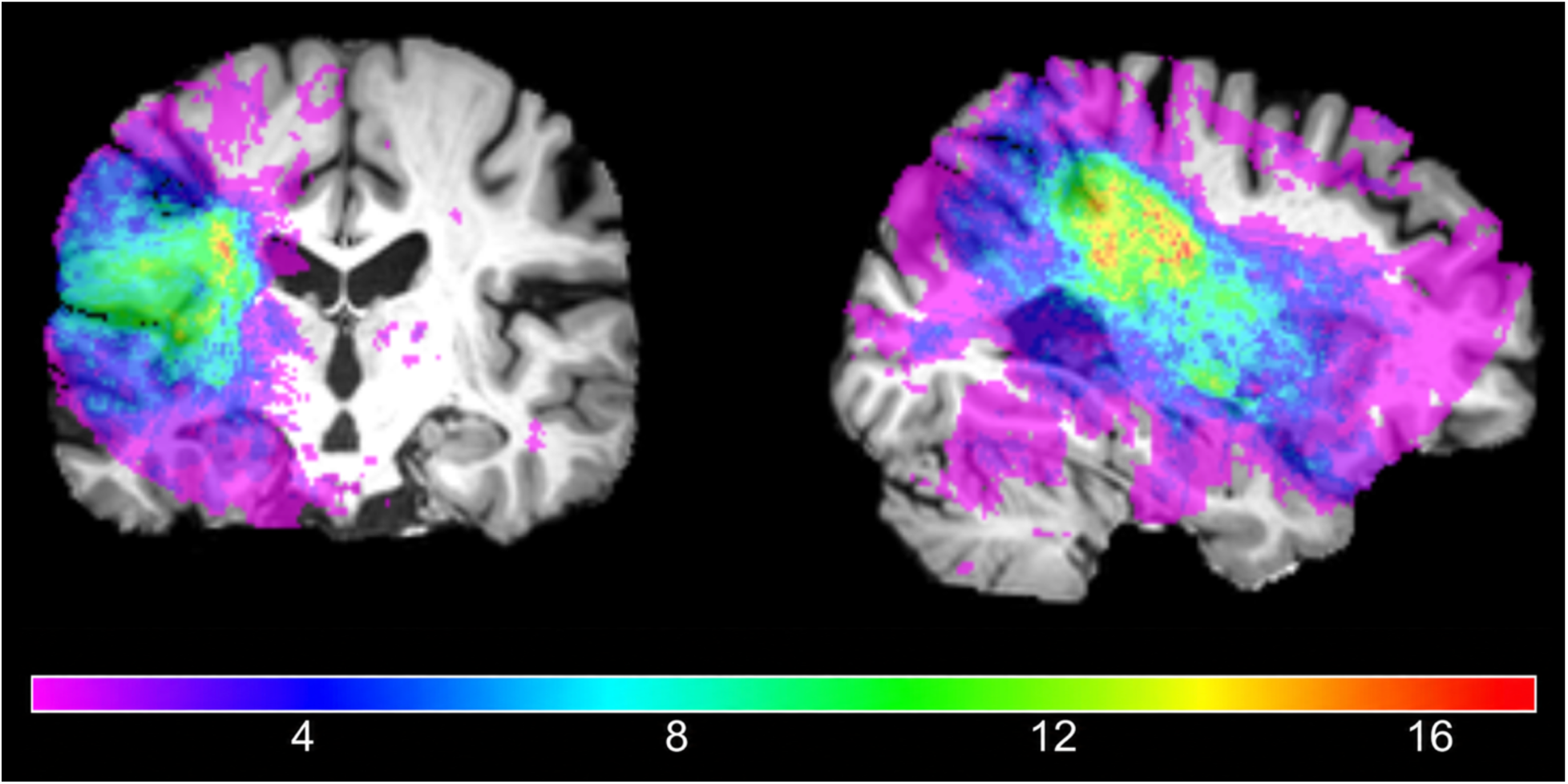
Lesion overlap map (*n*=102). Brains with left lesions were flipped left-right. Brain regions supplied by the middle cerebral artery have the highest concentration of lesions (red, yellow, and green), especially those overlapping the lateral corticospinal tract.

**Supplemental Figure S3:**
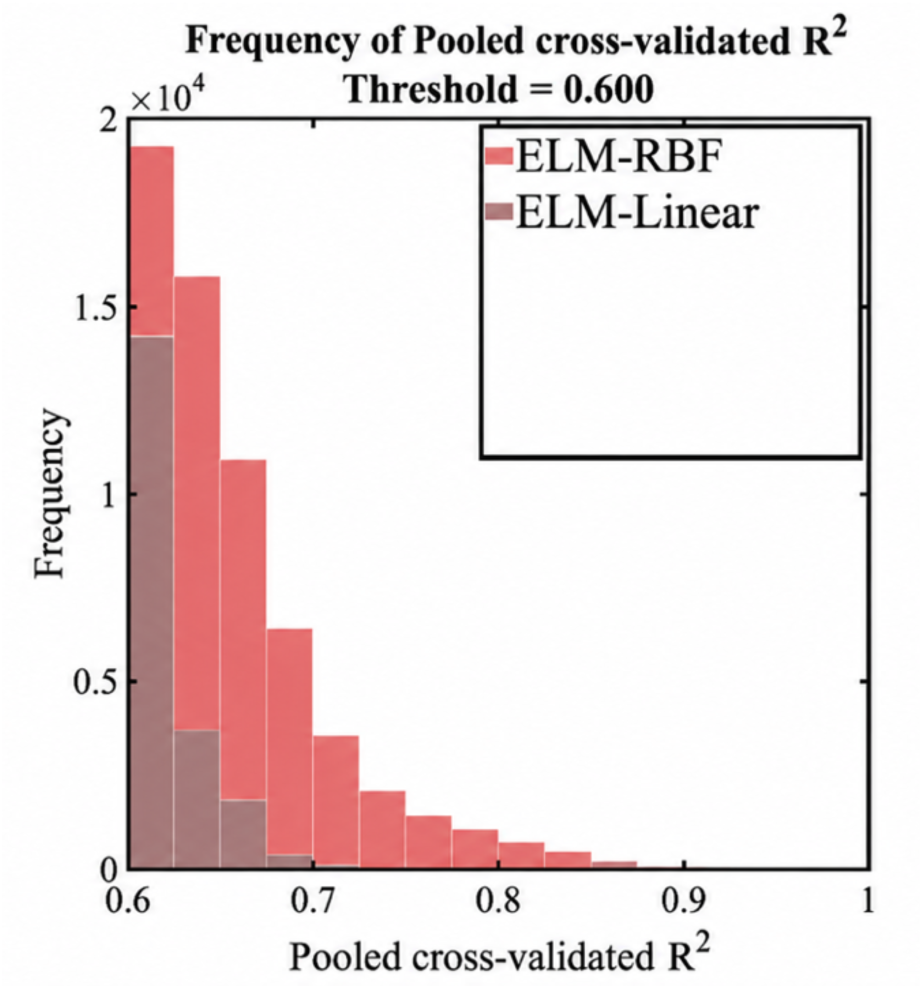
Histogram of pooled cross-validated R^2^ values for ELM models using RBF vs linear kernels. The RBF kernel outperformed the linear kernel.

**Supplemental Figure S4:**
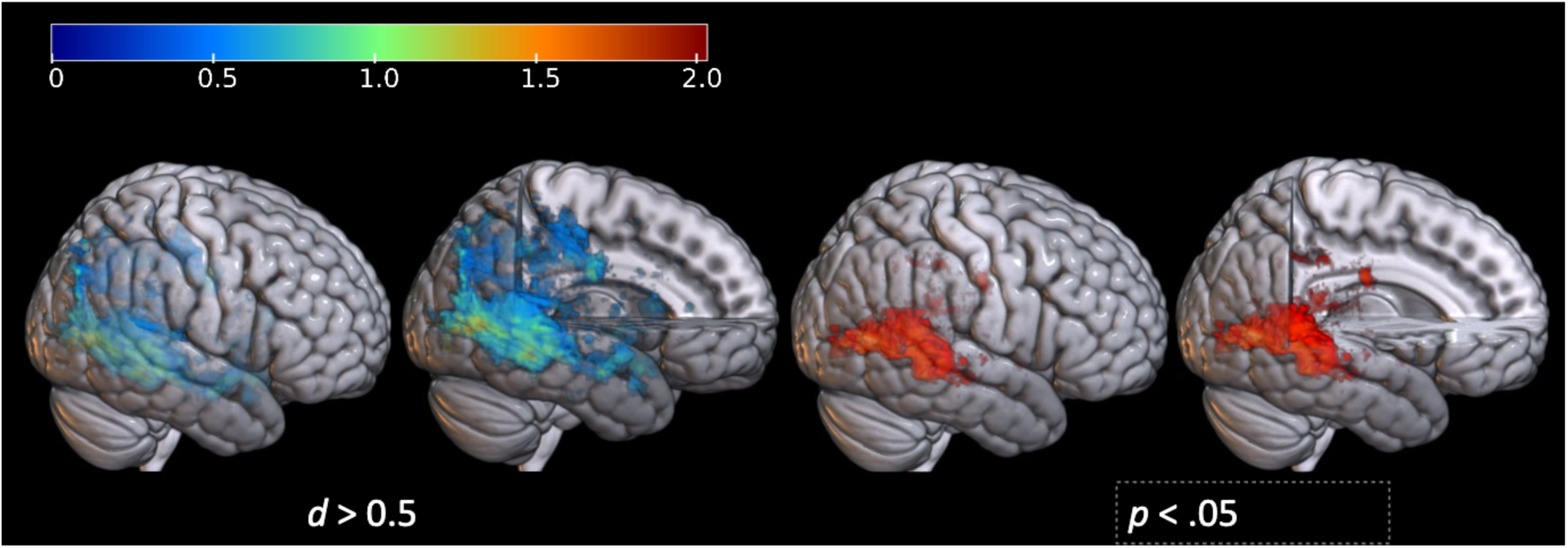
Voxel-based lesion symptom map. The leftmost brain is a surface rendering (in MRIcroGL) of the difference in nonuse between lesioned and nonlesioned brain voxels, expressed as a standardized mean difference (*d*). A threshold of 0.5 (moderate sized effect) was applied to this image, such that colored voxels show moderate to very large differences in nonuse between participants with and without lesions. The second image is the same but with a cutout to show the cingulate cortex. Lesioned voxels in red (right two images) were associated with statistically significantly greater nonuse.

## REFERENCES

1. Sterr A, Freivogel S, Schmalohr D. Neurobehavioral aspects of recovery: assessment of the learned nonuse phenomenon in hemiparetic adolescents. Arch Phys Med Rehabil. 2002;83(12):1726–1731.

2. Gauthier LV, Taub E, Mark VW, Perkins C, Uswatte G. Improvement after constraint-induced movement therapy is independent of infarct location in chronic stroke patients. Stroke. 2009;40(7):2468–2472. doi:10.1161/STROKEAHA.109.548347

3. Lindenberg R, Renga V, Zhu LL, Betzler F, Alsop D, Schlaug G. Structural integrity of corticospinal motor fibers predicts motor impairment in chronic stroke. Neurology. 2010;74(4):280–287. doi:10.1212/WNL.0b013e3181ccc6d9

4. Zhu LL, Lindenberg R, Alexander MP, Schlaug G. Lesion load of the corticospinal tract predicts motor impairment in chronic stroke. Stroke. 2010;41(5):910–915. doi:10.1161/STROKEAHA.109.577023

5. Lindenberg R, Zhu LL, Ruber T, Schlaug G. Predicting functional motor potential in chronic stroke patients using diffusion tensor imaging. Hum Brain Mapp. 2012;33(5):1040–1051. doi:10.1002/hbm.21266;

6. Lo R, Gitelman D, Levy R, Hulvershorn J, Parrish T. Identification of critical areas for motor function recovery in chronic stroke subjects using voxel-based lesion symptom mapping. Neuroimage. 2010;49(1):9–18. doi:10.1016/j.neuroimage.2009.08.044

7. Taub E, Uswatte G, Mark VW, Morris DM. The learned nonuse phenomenon: implications for rehabilitation. Eura Medicophys. 2006;42(3):241–256. doi:R33061687 [pii]

8. Gray CS, French JM, Bates D, CARTLIDGE NE, JAMES OF, Venables G. Motor recovery following acute stroke. Age Ageing. 1990;19(3):179–184.

9. Taub E. Movement in nonhuman primates deprived of somatosensory feedback. Exerc Sport Sci Rev. 1976;4(1):335–374.

10. Knapp HD, Taub E, Berman AJ. Movements in monkeys with deafferented forelimbs. Exp Neurol. 1963;7(4):305–315.

11. Sampanis DS, Riddoch J. Motor neglect and future directions for research. Front Hum Neurosci. 2013;7:110.

12. Laplane D, Degos JD. Motor neglect. J Neurol Neurosurg Psychiatry. 1983;46(2):152–158. doi:10.1136/jnnp.46.2.152

13. Yokoyama K, Hasegawa C, Kameyama M. Loss of Left-Sided Volitional Movements Caused by a Combined Lesion of theCorpus callosum and Right Hemisphere:‘Initiation Pseudohemiakinesia.’ Eur Neurol. 2000;44(2):86–89.

14. Garbarini F, Turella L, Rabuffetti M, et al. Bimanual non-congruent actions in motor neglect syndrome: a combined behavioral/fMRI study. Front Hum Neurosci. 2015;9:541.

15. Chamorro A, Marshall RS, Valls-Solé J, Tolosa E, Mohr JP. Motor Behavior in Stroke Patients With Isolated Medial Frontal Ischemic Infarction. Stroke. 1997;28(9):1755–1760. doi:10.1161/01.STR.28.9.1755

16. Likitjaroen Y, Suwanwela NC, Mitchell AJ, Lerdlum S, Phanthumchinda K, Teipel SJ. Isolated motor neglect following infarction of the posterior limb of the right internal capsule: a case study with diffusion tensor imaging-based tractography. J Neurol. 2012;259(1):100–105.

17. Manabe Y, Kashihara K, Ota T, Shohmori T, Abe K. Motor neglect following left thalamic hemorrhage: a case report. J Neurol Sci. 1999;171(1):69–71. doi:10.1016/S0022-510X(99)00246-4

18. Buxbaum LJ, Ferraro MK, Veramonti T, et al. Hemispatial neglect: Subtypes, neuroanatomy, and disability. Neurology. 2004;62(5):749–756.

19. Giesen HJ von, Schlaug G, Steinmetz H, Benecke R, Freund HJ, Seitz RJ. Cerebral network underlying unilateral motor neglect: evidence from positron emission tomography. J Neurol Sci. 1994;125(1):29–38.

20. Fiorelli M, Blin J, Bakchine S, Laplane D, Baron JC. PET studies of cortical diaschisis in patients with motor hemi-neglect. J Neurol Sci. 1991;104(2):135–142.

21. Watson RT, Heilman KM, Cauthen JC, King FA. Neglect after cingulectomy. Neurology. 1973;23(9):1003–1003. doi:10.1212/WNL.23.9.1003

22. Migliaccio R, Bouhali F, Rastelli F, et al. Damage to the medial motor system in stroke patients with motor neglect. Front Hum Neurosci. 2014;8:408.

23. Devinsky O, Morrell MJ, Vogt BA. Contributions of anterior cingulate cortex to behaviour. Brain J Neurol. 1995;118 (Pt 1):279–306. doi:10.1093/brain/118.1.279

24. Choi SY, Han SH, Jang SH, Park JH, Lee JW, Yun YJ. Pure visuospatial neglect due to cingulum bundle disconnection in right anterior cerebral artery infarction: a case report with diffusion tensor imaging analysis. Neurocase. 2026;32(5):209–214. doi:10.1080/13554794.2026.2723919

25. Coulthard E, Rudd A, Husain M. Motor neglect associated with loss of action inhibition. J Neurol Neurosurg Psychiatry. 2008;79(12):1401–1404. doi:10.1136/jnnp.2007.140715

26. Vilkki J. Visual hemi-inattention after ventrolateral thalamotomy. Neuropsychologia. 1984;22(4):399–408.

27. Sapir A, Kaplan JB, He BJ, Corbetta M. Anatomical correlates of directional hypokinesia in patients with hemispatial neglect. J Neurosci Off J Soc Neurosci. 2007;27(15):4045–4051. doi:10.1523/JNEUROSCI.0041-07.2007

28. Desmurget M, Reilly KT, Richard N, Szathmari A, Mottolese C, Sirigu A. Movement intention after parietal cortex stimulation in humans. Science. 2009;324(5928):811–813. doi:10.1126/science.1169896

29. Watson RT, Miller BD, Heilman KM. Nonsensory neglect. Ann Neurol. 1978;3(6):505–508. doi:10.1002/ana.410030609

30. Làdavas E, Umiltà C, Ziani P, Brogi A, Minarini M. The role of right side objects in left side neglect: a dissociation between perceptual and directional motor neglect. Neuropsychologia. 1993;31(8):761–773. doi:10.1016/0028-3932(93)90127-l

31. Kinoshita M, de Champfleur NM, Deverdun J, Moritz-Gasser S, Herbet G, Duffau H. Role of fronto-striatal tract and frontal aslant tract in movement and speech: an axonal mapping study. Brain Struct Funct. 2015;220(6):3399–3412. doi:10.1007/s00429-014-0863-0

32. Wolf SL, Catlin PA, Ellis M, Archer AL, Morgan B, Piacentino A. Assessing Wolf motor function test as outcome measure for research in patients after stroke. Stroke. 2001;32(7):1635–1639.

33. Morris DM, Uswatte G, Crago JE, Cook 3rd EW, Taub E. The reliability of the wolf motor function test for assessing upper extremity function after stroke. Arch Phys Med Rehabil. 2001;82(6):750–755. doi:10.1053/apmr.2001.23183

34. Uswatte G, Taub E, Morris D, Light K, Thompson PA. The Motor Activity Log-28: assessing daily use of the hemiparetic arm after stroke. Neurology. 2006;67(7):1189–1194. doi:10.1212/01.wnl.0000238164.90657.c2

35. Kuceyeski A, Maruta J, Relkin N, Raj A. The Network Modification (NeMo) Tool: elucidating the effect of white matter integrity changes on cortical and subcortical structural connectivity. Brain Connect. 2013;3(5):451–463.

36. Gauthier LV, Mark VW, Taub E, et al. Motor recovery from constraint induced movement therapy is not constrained by extent of tissue damage following stroke. Restor Neurol Neurosci. 2014;32(6):755–765.

37. Sozmen EG, Kolekar A, Havton LA, Carmichael ST. A white matter stroke model in the mouse: axonal damage, progenitor responses and MRI correlates. J Neurosci Methods. 2009;180(2):261–272.

38. Narayana PA, Zhou Y, Hasan KM, Datta S, Sun X, Wolinsky JS. Hypoperfusion and T1-hypointense lesions in white matter in multiple sclerosis. Mult Scler J. 2014;20(3):365–373.

39. Sachdev PS, Wen W, Christensen H, Jorm AF. White matter hyperintensities are related to physical disability and poor motor function. J Neurol Neurosurg Psychiatry. 2005;76(3):362–367. doi:76/3/362 [pii]

40. Hicks JM, Taub E, Womble B, et al. Relation of white matter hyperintensities and motor deficits in chronic stroke. Restor Neurol Neurosci. 2018;36(3):349–357.

41. Wei K, Tran T, Chu K, et al. White matter hypointensities and hyperintensities have equivalent correlations with age and CSF β-amyloid in the nondemented elderly. Brain Behav. 2019;9(12):e01457.

42. Fillmore PT, Phillips-Meek MC, Richards JE. Age-specific MRI brain and head templates for healthy adults from 20 through 89 years of age. Front Aging Neurosci. 2015;7. doi:10.3389/fnagi.2015.00044

43. Rademacher J, Bürgel U, Geyer S, et al. Variability and asymmetry in the human precentral motor system: a cytoarchitectonic and myeloarchitectonic brain mapping study. Brain. 2001;124(11):2232–2258.

44. Alqadah A, Hsieh YW, Morrissey ZD, Chuang CF. Asymmetric development of the nervous system. Dev Dyn. 2018;247(1):124–137.

45. Citation. Ohio Supercomputer Center. December 9, 2014. Accessed July 22, 2026. https://www.osc.edu/resources/getting_started/citation

46. Rafiei MH, Kelly KM, Borstad AL, Adeli H, Gauthier LV. Predicting improved daily use of the more affected arm poststroke following constraint-induced movement therapy. Phys Ther. 2019;99(12):1667–1678.

47. George SH, Rafiei MH, Gauthier L, Borstad A, Buford JA, Adeli H. Computer-Aided Prediction of Extent of Motor Recovery Following Constraint-Induced Movement Therapy in Chronic Stroke. Behav Brain Res. Published online 2017.

48. George SH, Rafiei MH, Borstad A, Adeli H, Gauthier LV. Gross motor ability predicts response to upper extremity rehabilitation in chronic stroke. Behav Brain Res. 2017;333:314–322.

49. Huang GB, Wang DH, Lan Y. Extreme learning machines: a survey. Int J Mach Learn Cybern. 2011;2(2):107–122. doi:10.1007/s13042-011-0019-y

50. Huang GB, Zhu QY, Siew CK. Extreme learning machine: Theory and applications. Neurocomputing. 2006;70(1):489–501. doi:10.1016/j.neucom.2005.12.126

51. Tang J, Deng C, Huang GB, Hou J. A fast learning algorithm for multi-layer extreme learning machine. In: 2014 IEEE International Conference on Image Processing (ICIP). 2014:175–178. doi:10.1109/ICIP.2014.7025034

52. Liu X, Deng C, Wang S, Huang GB, Zhao B, Lauren P. Fast and Accurate Spatiotemporal Fusion Based Upon Extreme Learning Machine. IEEE Geosci Remote Sens Lett. 2016;13(12):2039–2043. doi:10.1109/LGRS.2016.2622726

53. Laplane D, Degos JD. Motor neglect. J Neurol Neurosurg Psychiatry. 1983;46(2):152–158. doi:10.1136/jnnp.46.2.152

54. Ferbert A, Priori A, Rothwell JC, Day BL, Colebatch JG, Marsden CD. Interhemispheric inhibition of the human motor cortex. J Physiol. 1992;453:525–546. doi:10.1113/jphysiol.1992.sp019243

55. Takeuchi N, Tada T, Toshima M, Chuma T, Matsuo Y, Ikoma K. Inhibition of the unaffected motor cortex by 1 Hz repetitive transcranical magnetic stimulation enhances motor performance and training effect of the paretic hand in patients with chronic stroke. J Rehabil Med. 2008;40(4):298–303. doi:10.2340/16501977-0181

56. Buxbaum LJ, Varghese R, Stoll H, Winstein CJ. Predictors of Arm Nonuse in Chronic Stroke: A Preliminary Investigation. Neurorehabil Neural Repair. 2020;34(6):512–522. doi:10.1177/1545968320913554

57. Gauthier LV, Taub E, Mark VW, Barghi A, Uswatte G. Atrophy of spared gray matter tissue predicts poorer motor recovery and rehabilitation response in chronic stroke. Stroke J Cereb Circ. 2012;43(2):453–457. doi:10.1161/STROKEAHA.111.633255

58. Taub E, Uswatte G, Mark VW, et al. Method for enhancing real-world use of a more affected arm in chronic stroke: transfer package of constraint-induced movement therapy. Stroke J Cereb Circ. 2013;44(5):1383–1388. doi:10.1161/STROKEAHA.111.000559;

59. Gauthier LV, Nichols-Larsen DS, Uswatte G, et al. Video game rehabilitation for outpatient stroke (VIGoROUS): A multi-site randomized controlled trial of in-home, self-managed, upper-extremity therapy. EClinicalMedicine. 2022;43:101239.

60. Gauthier LV, Taub E, Perkins C, Ortmann M, Mark VW, Uswatte G. Remodeling the brain: plastic structural brain changes produced by different motor therapies after stroke. Stroke. 2008;39(5):1520–1525. doi:10.1161/STROKEAHA.107.502229

61. Xu H, Wang P, Ye Z, et al. The role of medial frontal cortex in action anticipation in professional badminton players. Front Psychol. 2016;7:1817.

62. Fox MD. Mapping Symptoms to Brain Networks with the Human Connectome. N Engl J Med. 2018;379(23):2237–2245. doi:10.1056/NEJMra1706158

63. Fornito A, Zalesky A, Breakspear M. The connectomics of brain disorders. Nat Rev Neurosci. 2015;16(3):159–172. doi:10.1038/nrn3901

